# Ketamine Induced Malleability of the Default Mode Network in Depression

**DOI:** 10.64898/2026.12.07.26369849

**Authors:** Frederick A. Bagdasarian, Randy L. Hirschtick, Jodi M. Gilman, Susan Whitfield-Gabrieli

**Affiliations:** Center for Precision Psychiatry, Department of Psychiatry, Massachusetts General Hospital, Harvard Medical School, Boston, MA; Center for Addiction Medicine, Department of Psychiatry, Massachusetts General Hospital, Harvard Medical School, Boston, MA; Department of Psychology, Northeastern University, Boston, MA, USA

## Abstract

Ketamine has emerged as a promising therapeutic for major depressive disorder (MDD), inducing rapid shifts, or malleability, in functional networks. The default mode network (DMN) has been implicated as a key network in MDD for therapeutic targeting, but parsing out impacts between differing DMN hubs relative to depressive symptoms is under-addressed. This study investigated the functional malleability of anterior and posterior DMN hubs following ketamine administration and its associations with depressive severity, leveraging longitudinal fMRI data on MDD and healthy control subjects. Data was accessed from the OpenNeuro repository consisting of 33 MDD and 22 Healthy Control subjects and was a double-blind and placebo-controlled crossover study. Ketamine was administered at 0.5 mg/kg concentration. Resting state functional MRI data was acquired at baseline, 2 and 10 days post-infusion. Functional connectivity relative to the medial prefrontal cortex (mPFC) and precuneus as seeds were investigated for associations with depressive severity. DMN malleability, defined as the change in DMN connectivity following ketamine infusion, was used as a dynamic biomarker of treatment efficacy. In MDD, depression severity was associated with stronger baseline DMN connectivity. This association weakened at 2 and 10 days post-ketamine. DMN malleability within the precuneus 2 days post-infusion was associated with depression severity scores at 10 days post-infusion. Results suggest functional heterogeneity within the DMN that is associated with MDD severity and ketamine response. Early ketamine-induced neural malleability may serve as an associative biomarker of subsequent depression outcomes, providing a potential avenue for precision-guided ketamine treatment in MDD.

## Introduction

Incidence of psychiatric illnesses such as major depressive disorder (MDD) has been increasing in the United States across adolescents and young adults over the past decade,^1^ a trend that has lingered and been exacerbated by the COVID-19 pandemic.^2^ Consequently, the search for fast-acting and efficacious therapies for depression are an urgent, unmet clinical need.

Promising clinical outcomes in depressive disorders have been reported from rapid advancements in therapeutic programs involving ketamine,^3,4^ psychedelics,^5,6^ TMS,^7,8^ and mindfulness techniques.^9^ Despite major advances and novel applications of psychiatric therapeutics, clinical decision-making remains largely trial-and-error, limiting the ability to model potential treatment response, assess psychiatric improvement, or firmly ascertain the durability of therapeutic benefit. As rapid-acting approaches for psychiatric interventions gain more prominence as high-potential candidates of neuroplastic modulation, investigation into biomarkers that precede behavioral evidence of clinical improvement are urgently needed. Such biomarkers would meaningfully inform treatment selection and maintenance strategies.

To advance personalized and precision medicine, associative modeling using neuroimaging biomarkers has emerged as a promising approach for characterizing individual differences in psychiatric outcomes and informing treatment selection. Indeed, functional connectivity (FC) derived from functional MRI (fMRI) has been used extensively in probing depression neurocircuitry, with dysregulation of the Default Mode Network (DMN) as a key depressive hallmark^10–12^ often manifesting as within-DMN hyperconnectivity.^13,14^ This has led to various fMRI paradigms in search of functional image-based biomarkers that may be associated with therapeutic response, but results are heterogeneous across group sizes, experimental design, treatment dosages and frequency, and analysis methods.^15,16^ That being said, key findings across studies point to regional hubs of the DMN as nodes central to depressive disorders and therapeutic response.

Our present analysis leveraged publicly available fMRI data of treatment resistant MDD subjects who received ketamine and placebo infusions with baseline and follow-up scans at two and ten days post-infusion, in addition to depressive phenotype data.^17^ The DMN regions of the medial prefrontal cortex (mPFC) and precuneus were used as primary seeds of interest for broad sampling of anterior and posterior DMN hubs. We first tested that ketamine reliably reduced depressive severity in this cohort. DMN connectivity was then tested for associations with depression severity at each timepoint. Next, we aimed to identify resting-state based, DMN-centric signatures of ketamine-induced shifts in brain activity in MDD subjects that may aid in better understanding MDD itself and ketamine’s role as a therapeutic facilitator. More precisely, we investigated the potential of DMN malleability, defined operationally in this work as change in DMN connectivity following ketamine infusion (ΔFC), as an associative index of reduced depressive outcomes.

## Materials and Methods

### Subjects and Data

Data was acquired from the NIMH Ketamine Mechanism of Action study available on OpenNeuro (Dataset ds005917),^17^ inclusive of subjects with treatment resistant MDD (N=33; 19F, 14M) and Healthy Controls (HC, N=22; 13F, 9M). Ages for subjects used ranged between 20 and 66 years and agreed to the study via informed consent. This dataset included three subjects with a bipolar disorder that were not included in the present analysis. Subjects were defined as treatment-resistant by having no response to at least one antidepressant trial and were medication free for a minimum of two weeks prior to the study. Infusions were performed via double-blind cross-over design of ketamine (0.5 mg/kg ketamine hydrochloride) and placebo (saline), with a two-week washout period between infusions. Other general inclusion and exclusion criteria may be found at the data source.^17^

Data included depression metrics of Montgomery-Åsberg Depression Rating Scale (MADRS) and Hamilton Rating Scales for Depression (HAMD-6, and HAMD-17) as psychological markers of depressive severity. The total N of subjects reporting MADRS scores was higher than the other phenotypes (supplemental **Tables S1, S2**) and thus MADRS scores were used for the primary association analyses. Imaging data included structural T1-weighted images and functional data acquired at baseline (B0; pre-infusion), two and ten days post-ketamine infusion (K2, K10), and two and ten days post-placebo infusion (P2, P10), acquired on a 3T GE Signa HDx scanner with an 8-channel head coil.

### Image Preprocessing

Preprocessing was performed using CONN^18^ release 25.b^19^ and SPM^20^ 25.01.02, using a modular preprocessing pipeline.^21^ Functional data were realigned using SPM^22^ with a least squares approach and a 6-parameter rigid body transformation,^23^ followed by motion and susceptibility corrections. Temporal misalignment was corrected with slice-timing correction.^24,25^ Outlier scans were identified using ART^26^ as acquisitions with framewise displacement >0.5 mm or global BOLD signal changes >3 standard deviations.^27,28^ Functional and anatomical data were coregistered using an SPM coregistration procedure^29^ with a normalized mutual information objective function.^30^ Data were normalized into MNI space, segmented into grey matter, white matter (WM), and CSF, and resampled to 2 mm isotropic voxels following normalization^28,31^ using SPM tools.^32,33^ Gaussian smoothing of 6 mm full width half maximum was used.

Denoising used a confound regression pipeline incorporating nuisance regressors^34^ derived from WM (5 regressors), CSF (5 regressors), 12 realignment parameters (3 translation, 3 rotation, and their first derivatives),^35^ outlier scans,^27^ and linear trends. A bandpass filter^36^ between 0.008 Hz and 0.09 Hz was used. WM and CSF regressors were identified following CONN’s CompCor method.^37,38^ CONN toolbox methods of quality control (QC) were used to affirm data validity,^39^ quality,^28,40,41^ and sensitivity^42^ and identification of extreme outliers for exclusion (**Table S3, Fig. S1**). Lastly, any sessions that had less than 5 minutes of fMRI data were excluded from analysis. Average framewise displacement across data after QC was 0.086 +/- 0.042 mm.

### First-level analysis

Seed-based connectivity maps and ROI-to-ROI connectivity were estimated to characterize patterns of functional connectivity. Seeds used were the medial prefrontal cortex (mPFC; MNI [−1, 47, −4]) and precuneus (MNI [−5, -49, 40]). MNI coordinates were taken from previous report ^3^ and defined with a 10mm sphere. Functional connectivity strength was represented by Fisher-transformed bivariate correlation coefficients from a weighted general linear model (weighted-GLM).^44^

### Group-level analyses

Voxel-wise Group statistics were performed using a General Linear Model (GLM).^45^ For each individual voxel a separate GLM was estimated with one independent sample per subject and one measurement per experimental condition, if applicable, and groups or other subject-level identifiers as independent variables. Voxel-level hypotheses used multivariate parametric statistics with random-effects across subjects and sample covariance estimation across multiple measurements. Cluster-level inferences were based on parametric statistics from Gaussian Random Field theory,^46,47^ using a combination of a cluster-forming p < 0.001 voxel-level threshold (at times with p < 0.01 as noted later in the text), and a familywise corrected p-FDR < 0.05 cluster-size threshold.^48^ Results of depressive phenotype scores and ROI-connectivity extractions were performed with GraphPad Prism version 11.0.0. Group numbers for each contrast are shown in **Table S4**.

## Results

Primary results are focused on the MDD group and how ketamine or placebo impacted functional connectivity relative to depressive phenotype outcomes to identify potential recovery biomarkers related to MDD specifically. Secondary voxel-wise analyses relative to the HC group and ketamine/placebo are reported in Supplemental Information for transparency.

### Depression severity is reduced following ketamine but not placebo

Severity of depression as assessed by clinical rating scores between treatments and timepoints were first tested with a mixed-effects analysis to identify general differences across the data. This was done using restricted maximum likelihood calculations for matched and repeated measures data, with day of phenotype recording modeled as a fixed effect with five repeated-measures levels (baseline [B0], 2 days post-ketamine [K2], 10 days post-ketamine [K10], 2 days post-placebo [P2], and 10 days post-placebo [P10]). Subjects were treated as random factor. Pairwise comparisons were performed between all reporting day pairs and resulting p values were corrected for multiple comparisons with the two-stage Benjamini, Krieger and Yekutieli method, FDR p<0.05. Ketamine significantly reduced all depression scores relative to baseline levels (**Fig. 1**). None of the post-placebo depression indices were significantly lower than baseline. Additionally, depression scores were significantly lower in the ketamine-infusion group compared to the placebo-infusion group via pairwise comparisons. Pairwise comparisons were made for matching (repeated) data only. That is, though B0 MADRS scores have N=32, K10 MADRS has N=26, and thus the pairwise contrast between these timepoints has N=26 in totality. Summary N per cognitive score are in **Table S1**, and all p and q values for each contrast are reported in **Table S2**.

**Figure 1:**
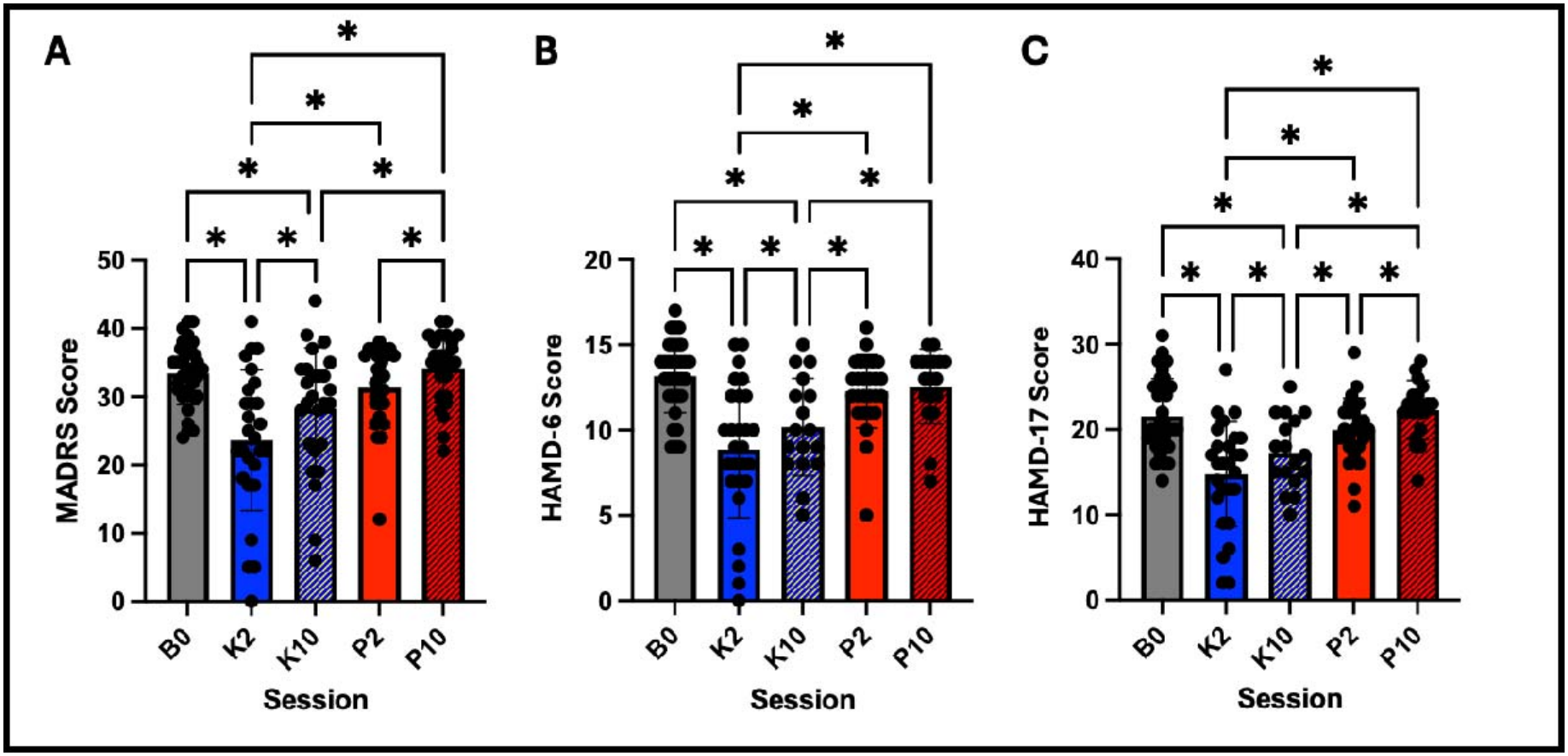
Depressive phenotype scores for MDD group are significantly lower relative to baseline following ketamine, but not placebo, for (A) MADRS, (B) HAMD-6 and (C) HAMD-17. Each phenotype was tested with a mixed-effects analysis for repeated measures and multiple comparisons, FDR p<0.05. K2, K10 and P2, P10 are 2 and 10 days post-infusion of ketamine and placebo, respectively.

We followed this up with multivariable modeling via multi-linear regression of MADRS while controlling for baseline values, treatment, day post-treatment, age, sex, the sequence (ketamine to placebo; placebo to ketamine) of the cross-over design, and treatment*day interaction (**Table S5**). This was only performed with the MADRS scores due lower N in the other available depression phenotype indices. The regression model used for this analysis was significant (p<0.0001). More precisely, MADRS had significant associations with day post-infusion (p=0.0167), treatment (p=0.0034), and age (p=0.0154). Importantly, no association was found with the treatment*day interaction, nor for the sequence of infusion randomization.

### Associations Between Depression Scores and Connectivity

For each timepoint and treatment, voxel-wise associations between MADRS scores and seed-based FC were performed to identify neural hubs of depression severity. Prior to treatment, MADRS scores were positively associated (voxel-threshold p<0.01) with DMN connectivity for the mPFC (**Fig. 2A)** and precuneus (**Fig. 2B**) seeds, with observed local coherence in both cases. DMN-to-seed FC became less associated with MADRS scores following ketamine, but there was still an association in the placebo group at P10 for both seeds. We note that the threshold of p<0.01 was used in **Fig. 2**. The stricter threshold of p<0.001 may be found in **Fig. S2**, with supporting results.

**Figure 2:**
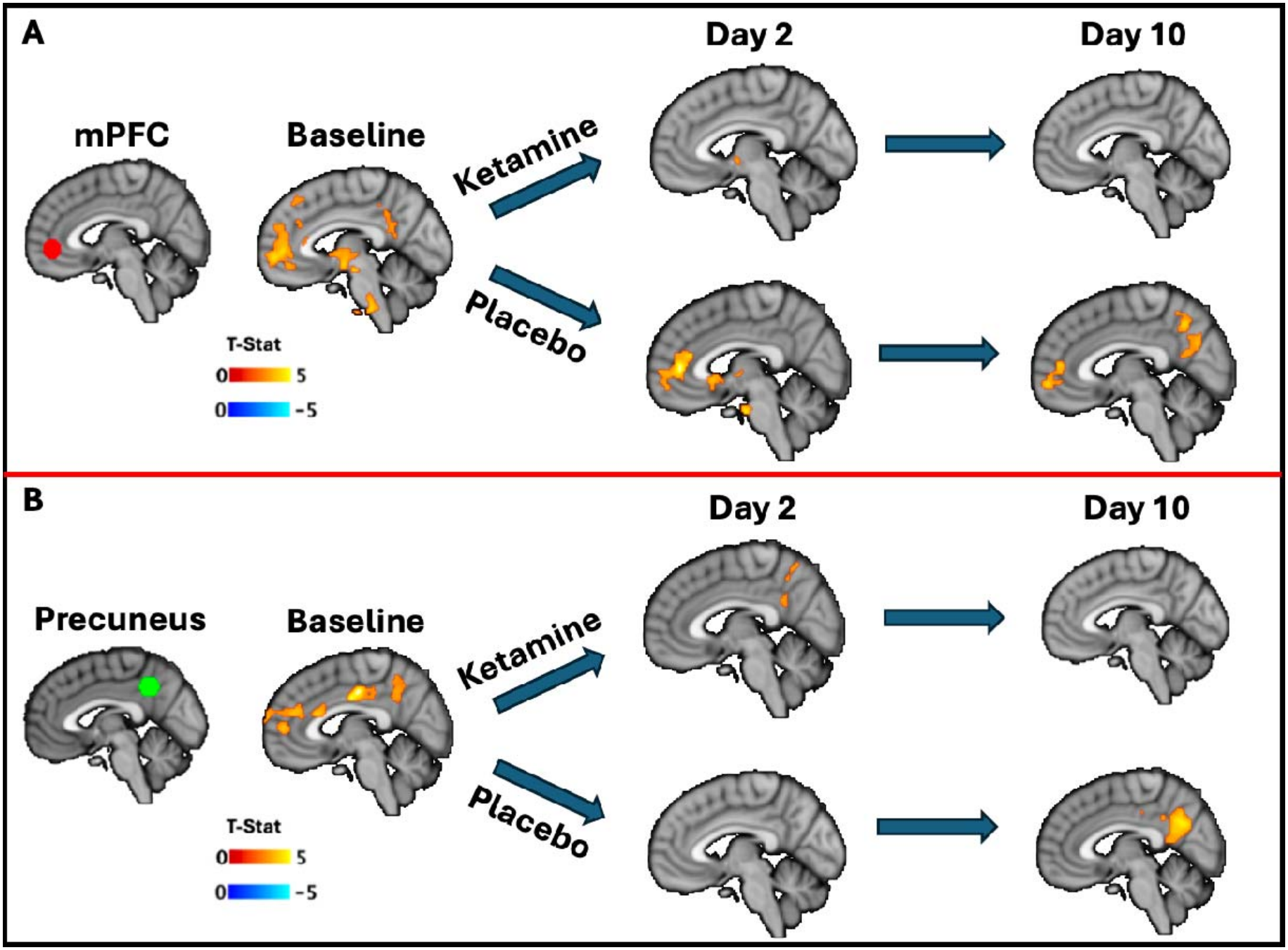
MADRS scores show a potential positive association with FC relative to the DMN with seeds of the (A) mPFC and (B) Precuneus, which dissipate in the days following a single dose ketamine infusion. Random Field Theory statistics were used, cluster-forming p < 0.01 voxel-level threshold and familywise corrected p-FDR < 0.05 cluster-size threshold. For baseline, N=30. For KET Day 2 N=24, Day 10 N=27. For PLCB Day 2 N=25, Day 10 N=24.

### Ketamine-Induced DMN Malleability FC may be Associated MADRS Scores

A seed-to-voxel analysis examined if ketamine-induced changes in connectivity between K2 and B0 (i.e., functional malleability) may be associated with K10 MADRS scores. A within-subject contrast of K2>B0 was specified to quantify this (ΔFC_K2-B0_), and K10 MADRS scores were used as a continuous covariate of interest. The precuneus seed analysis revealed a significant cluster at MNI [-18, -58, 14], referred to as the malleability cluster (MBC), that was positively associated with MADRS at K10 (**Fig. 3**). No clusters were found when testing this malleability association in the placebo-MDD group.

**Figure 3:**
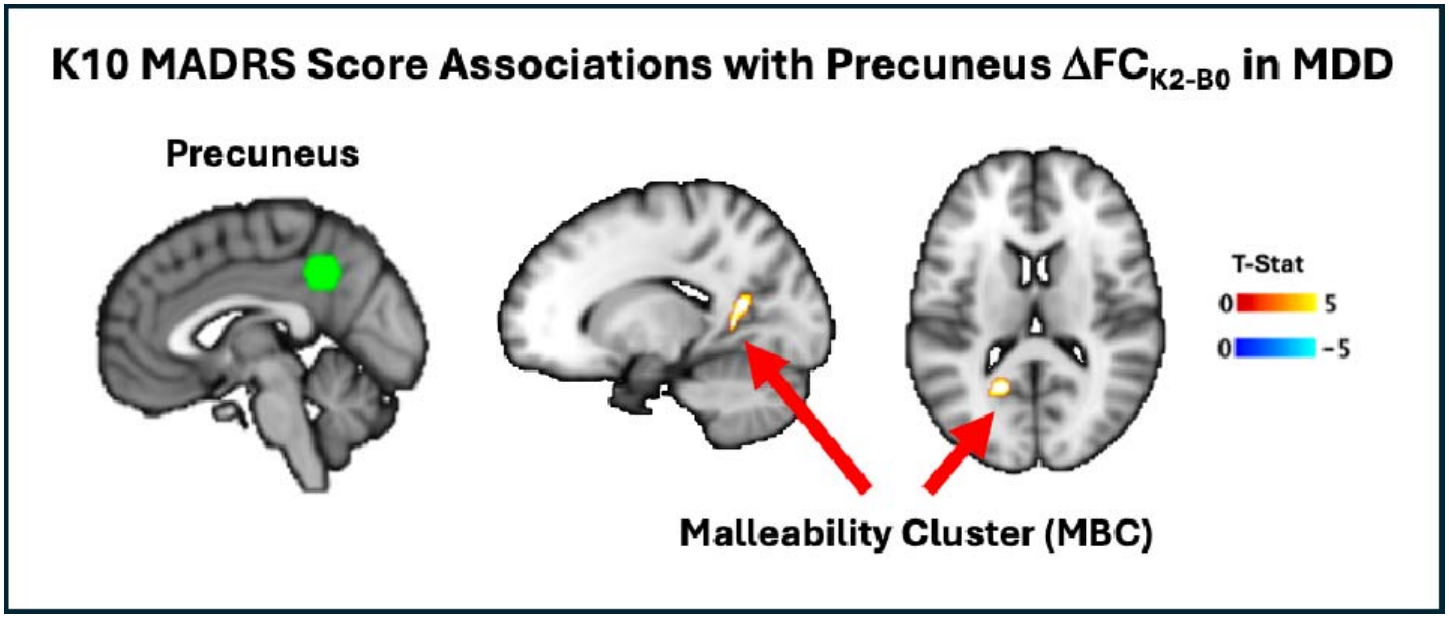
ΔFC_K2-B0_ within the precuneal region shows a positive association with K10 MADRS scores. Random Field Theory statistics were used, cluster-forming p < 0.01 voxel-level threshold and familywise corrected p-FDR < 0.05 cluster-size threshold.

Following this group-level analysis of imaging data, we extracted the MBC to illustrate this association from **Fig. 3** more clearly via a simple linear regression (supplemental, **Fig. S3**). Following, we performed multilinear regression modeling of K10 MADRS against ΔFC_K2-B0_ while controlling for baseline phenotype scores, age and sex (**Table 1**). The regression model was found to be significant, and within the model ΔFC_K2-B0_ and the intercept were significant factors in the analysis. Residual diagnostics indicated no major violations of model assumptions of normality, homoscedasticity, or influential observations (supplemental, **Fig. S3**). We also tested the model with the sequence of the cross-over design (either ketamine for the first infusion followed by placebo for the second, or vice versa) as a covariate (not shown). This was found to not be a significant variable, while maintaining the significance of the variables indicated in **Table 1**, providing evidence of minimal carry-over effects.

**Table 1:** Multivariable Modeling of MADRS scores as a function of functional malleability by ketamine. Modeling accounted for baseline scores, malleability (change in connectivity between baseline and two-days post ketamine, cluster identified in Fig. 3; ΔFC_K2-B0_), age, and sex. Bold indicates significant factors in the model.

| MADRS(K10) ~ Intercept + ΔFC<sub>K2-B0</sub> + MADRS(B0) + Age + Sex |
|---|
| **Precuneus-MBC FC** |
| **Regression: P=0.0006**<br>**Intercept: P=0.0008; β=40.86**<br>MADRS(B0): P=0.5699; β=-0.1483<br>**ΔFC<sub>K2-B0</sub>: P=0.0001; β=19.21**<br>Age: P=0.2557; β=-0.1474<br>Sex: P=0.9894; β=-0.03475<br>R<sup>2</sup>=0.6863 |

### Impacts of Ketamine and Placebo on DMN and CEN Connectivity

In comparing baseline to post-infusion connectivity, mPFC connectivity reduced to the angular/occipital cortex at K2 and K10, as well as reductions to the precuneus and dlPFC at K10 (**Fig. 4A, B**). Contrasts of baseline to P2 and P10 (**Fig. 4C, D**) did not yield similar spatial changes, though at P10 there were some minor reductions in connectivity to the ACC (**Fig. 4D**).

**Figure 4:**
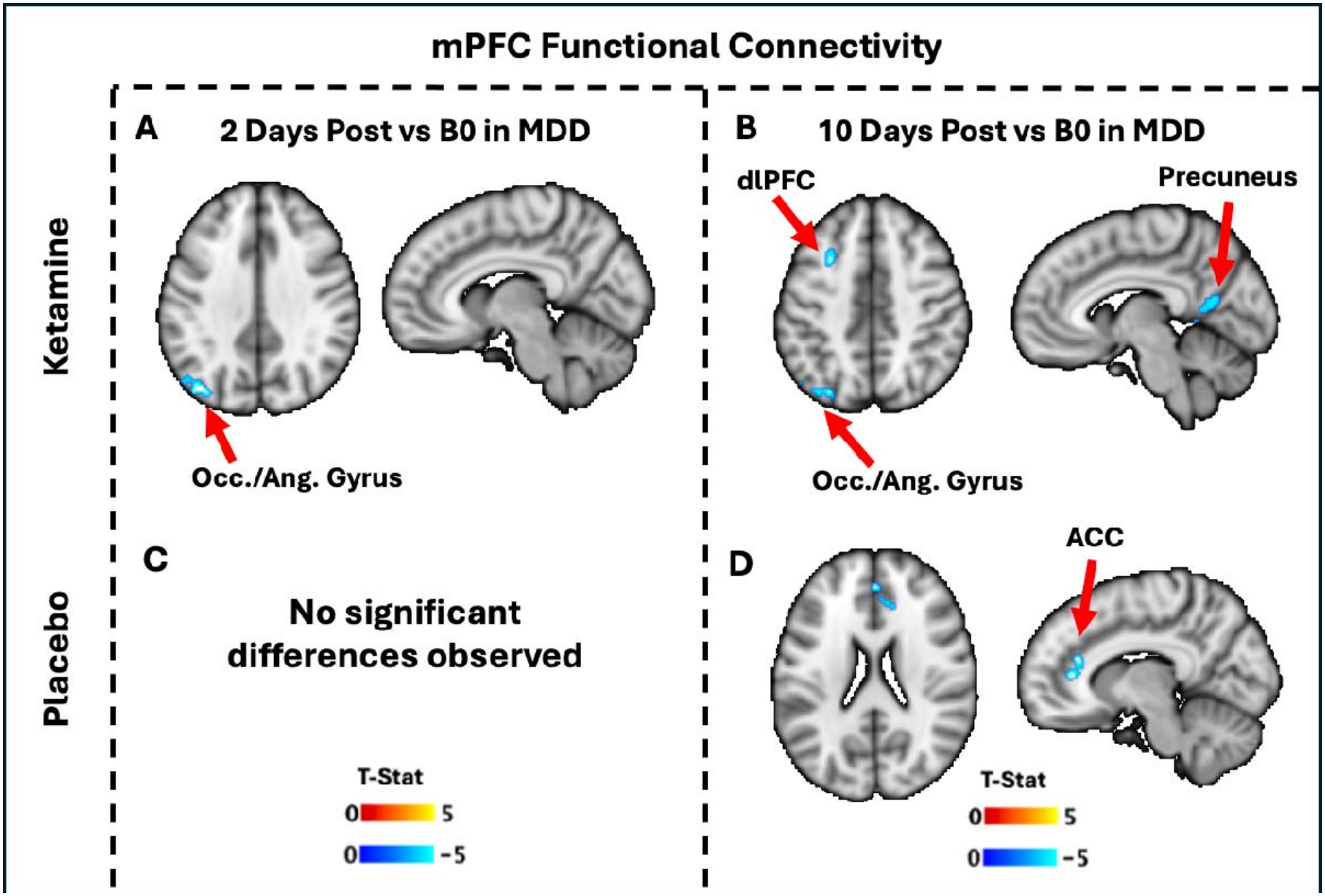
mPFC seed results. Illustrated are changes in FC relative to baseline from ketamine at (A) two- and (B) ten-days post-infusion, as well as placebo at (C) two- and (D) ten-days post-infusion. Random Field Theory statistics were used, cluster-forming p < 0.001 voxel-level threshold and familywise corrected p-FDR < 0.05 cluster-size threshold.

Concerning the precuneus seed, we observed reduced connectivity to the left dlPFC for both ketamine (**Fig. S5 A, B**) and placebo (**Fig. S5 D, C**) at both timepoints post-infusion. P10 vs B0 also yielded reduced connectivity to the angular gyrus and parts of the precuneus. Additionally, the only difference between HC and MDD was observed at K10 (**Fig. S6**) within the precuneus. Differences between timepoints for HC are in the Supplemental (**Fig. S7**). No differences were observed from within-MDD contrasts of K2 vs P2, or K10 vs P10.

## Discussion

The rising prevalence of depression underscores the urgent need for novel treatments and advanced analytical approaches to optimize therapeutic outcomes and advance precision care. The present study utilized freely available data reported previously by Evans et al.,^49^ in which single-dose ketamine and placebo infusions were applied to treatment resistant MDD subjects and evaluated through functional imaging analyses. A primary focus of their work was on connectivity relative to the PCC (6mm sphere; MNI [0, -52, 27]), with central findings implicating the DMN, Salience Network (SAL), and Central Executive Network (CEN). More precisely, it was reported that ketamine may normalize connectivity between the SAL and DMN in MDD within two days, in addition to shifts in DMN-CEN connectivity at two days post-infusion reflected as an increase between the PCC (DMN) and ACC (CEN). Additionally, an important key finding from their supplemental analysis was a positive association between FC (PCC-Insula) and MADRS changes between baseline and K2, affirming the presence of phenotype-connectivity associations and warranting further analysis on such relations. Specifically, we sought to build on this report by (a) parsing out the DMN into anterior and posterior nodes for connectivity assessment, (b) identifying voxel-wise associations between phenotypes and connectivity, and (c) ascertaining if there is an association between early shifts in connectivity (ΔFC_K2-B0_; malleability) and phenotype outcomes at a later time point (K10 MADRS). Collectively, the findings of Evans et al. and our expanded analysis emphasize the centrality of the DMN in ketamine-induced modulations in MDD as it relates to depressive outcomes.

The DMN has long been established as a key network in MDD characterization in general,^50^ with theorized links to MDD-based rumination.^51,52^ Although studies differ substantially in treatment protocols, imaging methods, and analytical approaches, several ketamine-sensitive brain regions have consistently emerged as key functional modulators and associative markers of outcome, such as the anterior cingulate cortex,^53^ amygdala,^54^ hippocampus,^55^ mPFC and precuneus.^56^ A commonality across these studies, however, is the general feature of the DMN as a key biomarker. As such, we focused on the mPFC and precuneus as core anterior and posterior hubs of the DMN in the present work to guide our investigation of changes in DMN functional connectivity following ketamine infusion, of which we refer to as functional malleability.

While we did not observe direct baseline differences between HC and MDD DMN connectivity, we did observe a positive association between DMN-wide connectivity in relation to MADRS scores at baseline in MDD (**Fig. 2**). Importantly, it appears that this association tapers out as quickly as two days and at least up to ten days following ketamine, but not for placebo. Depression scores reliably reduce following ketamine relative to baseline levels and placebo (**Fig. 1**), suggesting that ketamine disrupts the relationship between depressive severity and DMN connectivity. These results imply the importance of associations between depression severity and DMN connectivity as an important investigative context, as opposed to DMN hyperconnectivity being a general feature of MDD as a whole. As speculated by other work, lack of differences between HC and MDD at baseline may be due to depressive subtype differences unaccounted for in the data, as well as varying considerations and definitions for treatment resistant depression in which FC characterizations can be highly context specific,^49^ rendering it difficult to observe group differences. Together, these findings support the utility of the DMN for understanding treatment-related network plasticity in individuals with more severe symptoms. Such individual variations provide strong backing for individualized approaches in precision psychiatry, where group-level interpretations may not elucidate the full picture.

Differential findings between the mPFC and precuneus suggest these canonical DMN hubs may capture distinct aspects of depressive networks and treatment response to ketamine. Whereas early precuneus malleability (**Fig. 3**, **Table 1**) was associated with later MADRS scores, mPFC connectivity appeared to be more sensitive to disease state (MDD>HC at K10; **Fig. S5**) and ketamine-specific effects within MDD (**Fig. 4**). Because the present analysis is focused on a single dataset, these findings motivate future work evaluating whether early functional malleability in precuneus connectivity can improve interpretations of individual treatment response. Results also warrant an investigation of functional malleability in the more acute phases by conducting fMRI within a few hours after ketamine infusion with additional imaging follow ups at two days post-treatment to identify if earlier-stage malleability can improve such inferences. Indeed, activity related to negative emotional processing in the mPFC and precuneus have been reported to reduce following oral ketamine in as short as two hours after dosing in depressive subjects,^56^ supporting this consideration.

We note important contrasts between ketamine and placebo in our analysis. We observed a reduction in FC from the mPFC to the dlPFC / middle frontal gyrus (**Fig 4**), a core node of the central executive network (CEN), following ketamine that was not similarly evident following placebo. In contrast, with the precuneus seed, DMN-CEN connectivity changes were relatively comparable between ketamine and placebo conditions (**Fig. S5**). Because these patterns weren’t observed for the HC group (**Fig. S7**), it raises the possibility that precuneus-dlPFC connectivity reflects nonspecific processes associated with repeated testing, treatment expectancy, or other contextual features unique to the individuals in the present cohort rather than pharmacological effects of ketamine itself. Conversely, the selective modulation of mPFC-dlPFC connectivity following ketamine may indicate the mPFC is more sensitive to treatment-specific reorganization of DMN-CEN interactions.

More broadly, these observations may have implications for other techniques used for depressive outcomes, such as mindfulness-based fMRI neurofeedback (mbNF). Our group found benefits from mbNF in subjects with depressive/affective disorders and strong evidence to support its utility as a DMN connectivity modulator for improved outcomes in adolescents.^57^ Additionally, that study found depression severity scores were associated with FC from the mPFC to subgenual ACC (sgACC); as mPFC-sgACC FC reduced, so did depression scores. Interestingly, the contrast of sgACC-mPFC connectivity relative to our identification of precuneus-MBC connectivity could reflect treatment-dependent hubs of DMN-phenotype modulations. Furthermore, in the mbNF paradigm, activity in the DMN is reportedly lower relative to the CEN.^57^ In line with the theory that DMN dysfunction by frontoparietal control systems like the CEN is a contributor to self-oriented thought,^58,59^ this result was speculated to highlight CEN control over the DMN as a means of mitigating rumination.^60,61^ This isn’t limited to mbNF paradigms; the dlPFC is also considered a key target in transcranial magnetic stimulation (TMS) for DMN-CEN normalization, corresponding to improved depressive symptoms.^62^ These observations raise the possibility that ketamine-induced network reorganization could provide a favorable neurobiological context for subsequent interventions targeting DMN malleability.

This mPFC-dlPFC desynchronization may nonetheless support a dual-pronged network approach of ketamine-priming for additional therapeutic intervention, such as mbNF and/or TMS, during the DMN malleability window. We acknowledge that this is a highly speculative hypothesis. However, future work could evaluate whether ketamine-induced network plasticity facilitates subsequent therapeutic paradigms (e.g. mbNF, TMS) and associated salubrious outcomes.

The present work must address a few limitations. We didn’t observe changes relative to the SAL as reported by Evans et al.^49^ N per timepoint and treatments were comparable across works, so this could be due to our seed placement more centrally in the precuneus and/or PCC/precuneus interface (10 mm sphere; MNI (−5, -49, 40)], differing preprocessing methods, and variation in thresholding criteria. Phenotype-FC association maps (**Fig. 2**) have a significance threshold of p<0.01, higher than what is typically recommended at p<0.001.^63^ We present these findings as exploratory and hypothesis generating and note that we did observe some significance at the stricter threshold for baseline (**Fig. S2**), with confirmatory trends following ketamine and placebo particularly for the precuneus results at the 10-day timepoint. Though the sample size is relatively modest, the goal of this work was for preliminary and post-hoc analyses to provide context to, and inform, future work involving ketamine-induced modulations of the DMN in individuals with MDD. Given the preliminary investigational nature of these analyses, findings should be interpreted cautiously pending replication in an independent cohort.

In summary, our results found that DMN malleability, particularly within the precuneus, may be an appropriate target to aid in interpretation of individual outcomes as it relates to depression and ketamine therapy. In the present cohort, ketamine resulted in DMN malleability that corresponded to reduced MADRS scores at later timepoints, whereas placebo did not. We also indicate other brain networks, such as the CEN, that may be implicated as it relates to ketamine-induced modulations in general in MDD. Rather than behaving as a unitary network, our results suggest functional heterogeneity of the DMN as it relates to MDD severity and ketamine response. In line with earlier reporting of this data,^49^ our findings may help inform future biomarker development, clinical interpretations of ketamine treatment, and combined therapeutic strategies with other methods such as TMS^62^ and mbNF.^57^

## Data Availability

All data used for the study are available online at the OpenNeuro repository (https://openneuro.org/datasets/ds005917/versions/1.1.0)

## Acknowledgements

We acknowledge the Tommy Fuss Fund in recognition of the need to accelerate research in the area of mental health and to foster scientific collaboration among institutions. We also acknowledge the work and labor for the original project conceptualization and data acquisitions that were conducted through the NIMH Ketamine Mechanism of Action study.

## Author Contributions

FB, JMG, and SGW conceptualized the project and hypotheses to test. FB led data analysis and manuscript writing. All authors read, edited, and approved the manuscript.

## AI Declaration

During the preparation of this work, no generative AI or AI-assisted technologies were used.

