## Supplemental_Information for "Ketamine Induced Malleability of the Default Mode Network in Depression"

***Data used for phenotype analysis***

**Table S1** notes all the data available for phenotype analysis.

| **N Per Test*Timepoint** | | | |
| --- | --- | --- | --- |
| **Timepoint** | **MADRS** | **HAMD-6** | **HAMD-17** |
| B0 | 32 | 32 | 32 |
| K2 | 27 | 27 | 27 |
| K10 | 26 | 17 | 17 |
| P2 | 26 | 26 | 26 |
| P10 | 26 | 18 | 18 |

Table S1: Totality of participant (N) depressive phenotype data available from the OpenNeuro data source.

Between timepoint and group comparisons with a mixed-effects model was performed with matched datasets, with total N (n1, n2), q and p-values noted in **Table S2**.

Table S2: Phenotype pairwise contrasts with significant p and q-values. Mixed-effects analysis with multiple comparisons and repeated measures, FDR p<0.05. Red asterisks notes significance

| **MADRS** | | | | | **HAMD-6** | | | | | **HAMD-17** | | | | |
| --- | --- | --- | --- | --- | --- | --- | --- | --- | --- | --- | --- | --- | --- | --- |
| **Test details** | **n1** | **n2** | **q value** | **P Value** | **Test details** | **n1** | **n2** | **q value** | **P Value** | **Test details** | **n1** | **n2** | **q value** | **P Value** |
| **B0** vs. **K10*** | 26 | 26 | 0.0139 | 0.0308 | **B0** vs. **K10*** | 17 | 17 | 0.0296 | 0.0188 | **B0** vs. **K10*** | 17 | 17 | 0.0158 | 0.0151 |
| **B0** vs. **K2*** | 27 | 27 | 0.0002 | <0.0001 | **B0** vs. **K2*** | 27 | 27 | 0.0001 | <0.0001 | **B0** vs. **K2*** | 27 | 27 | 0.0002 | <0.0001 |
| **B0** vs. **P10** | 26 | 26 | 0.1505 | 0.4778 | **B0** vs. **P10** | 18 | 18 | 0.3419 | 0.4884 | **B0** vs. **P10** | 18 | 18 | 0.253 | 0.4819 |
| **B0** vs. **P2*** | 26 | 26 | 0.0572 | 0.1453 | **B0** vs. **P2** | 26 | 26 | 0.0702 | 0.0892 | **B0** vs. **P2** | 26 | 26 | 0.1474 | 0.2527 |
| **K10** vs. **K2*** | 24 | 24 | 0.0014 | 0.0013 | **K10** vs. **K2*** | 16 | 16 | 0.0321 | 0.0283 | **K10** vs. **K2*** | 16 | 16 | 0.0374 | 0.057 |
| **K10** vs. **P10*** | 22 | 22 | 0.0139 | 0.0307 | **K10** vs. **P10*** | 13 | 13 | 0.0378 | 0.042 | **K10** vs. **P10*** | 13 | 13 | 0.0046 | 0.0035 |
| **K10** vs. **P2** | 22 | 22 | 0.1329 | 0.3798 | **K10** vs. **P2*** | 14 | 14 | 0.0321 | 0.0305 | **K10** vs. **P2*** | 14 | 14 | 0.0262 | 0.0347 |
| **K2** vs. **P10*** | 24 | 24 | 0.0002 | 0.0001 | **K2** vs. **P10*** | 17 | 17 | 0.0065 | 0.0031 | **K2** vs. **P10*** | 17 | 17 | 0.0006 | 0.0002 |
| **K2** vs. **P2*** | 24 | 24 | 0.0017 | 0.0021 | **K2** vs. **P2*** | 24 | 24 | 0.0012 | 0.0004 | **K2** vs. **P2*** | 24 | 24 | 0.0016 | 0.0009 |
| **P10** vs. **P2*** | 25 | 25 | 0.002 | 0.0032 | **P10** vs. **P2** | 17 | 17 | 0.3423 | 0.5434 | **P10** vs. **P2*** | 17 | 17 | 0.0262 | 0.0349 |

***Data used for imaging analysis***

Imaging data were excluded based on the preprocessing and QC criteria established in CONN toolbox, as well as if the final preprocessed data had less than 5 minutes of total imaging data. Following these steps, **Table S3** indicates the N for imaging data that survived our preprocessing.

|  |  | **Baseline (B0)** | **Day 2 Post-Ketamine (K2)** | **Day 10 Post-Ketamine (K10)** | **Day 2 Post-Placebo (P2)** | **Day 10 Post-Placebo (P10)** |
| --- | --- | --- | --- | --- | --- | --- |
| MDD | Total Scans | 33 | 27 | 28 | 26 | 26 |
|  | Analysis | 30 | 24 | 27 | 24 | 24 |
| HC | Total Scans | 22 | 19 | 14 | 17 | 15 |
|  | Analysis | 18 | 16 | 10 | 14 | 12 |

Table S3: Total number of scans collected for MDD and HC groups and number used in imaging Analysis for each condition (B0, K2, etc) after preprocessing.

Additionally, contrasts were only performed for subjects with matched data (either between timepoints or treatments). **Fig. S1** illustrates this for an example association between K10 MADRS scores and change in connectivity between B0 and K2 (see **Table 1** in manuscript) following preprocessing and QC. For any contrast between timepoints, subjects were only included if they had matching data (e.g., if subject X had imaging data for B0 but not K10, that subject was not included a specific analysis such as K10>B0 connectivity contrasts). A summary of total subjects used per contrast is represented in **Table S4**.

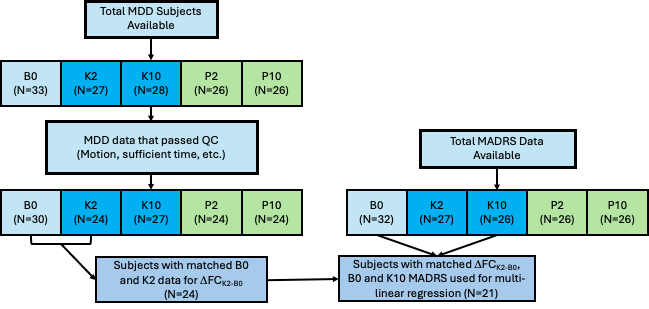

Figure S1: Sample flow diagram showing number of participants included in a multilinear regression analysis

|  | **Contrast** | **N (MDD)** | **N (HC)** |
| --- | --- | --- | --- |
| Within Groups | K2>B0 | 24 | 15 |
|  | K10>B0 | 27 | 8 |
|  | P2>B0 | 24 | 13 |
|  | P10>B0 | 23 | 9 |
|  | K2 > P2 | 20 | 14 |
|  | K10 > P10 | 23 | 9 |
| Between Groups | MDD > HC @ B0 | 30 | 18 |
|  | MDD > HC @ K2, K10 | 24, 28 | 16, 9 |
|  | MDD > HC @ P2, P10 | 25, 24 | 14, 12 |
| Phenotype Modeling | MADRS @ B0 | 30 | N/A |
|  | MADRS @ K2, K10 | 23, 26 | N/A |
|  | MADRS @ P2, P10 | 25, 24 | N/A |
|  | K10 MADRS ~ K2 > B0 | 21 | N/A |
|  | P10 MADRS ~ P2 > B0 | 22 | N/A |

Table S4: N of data used per imaging contrast for each group. Contrasts within groups between timepoints are inclusive of subjects with data at both timepoints.

***Depressive Phenotype Multivariable Analysis***

**Table S5:** Multivariable Modeling of MADRS scores after drug infusions. Modeling accounted for baseline scores, treatment assignment, day post-treatment, day (post-infusion), age, sex, sequence (assignment of placebo or ketamine for first infusion), and treatment*day interaction. Bold indicates significant factors in the model.

MADRS(Post-infusion) ~ Intercept + MADRS(B0) + Treatment + Day + Age + Sex + Sequence + Day*Treatment

**Regression: P<0.0001**

Intercept: P=0.0063; β=18.98

MADRS(B0): P=0.1080; β=0.2765

**Treatment: P=0.0034; β=8.050**

**Day: P=0.0167; β=0.6407**

**Age: P=0.0154; β=-0.1977**

Sex: P=0.7554; β=0.4953

Sequence: P=0.1388; β=2.332

Day*Treatment: P=0.4478; β=-0.2845

R^2^=0.2846

***Depressive Phenotype-fMRI Analyses***

In the main text, MADRS associations with functional connectivity are represented with voxel-wise threshold of p<0.01 to better delineate DMN connectivity associations with MADRS scores. **Fig. S2** shows the MADRS associations with the stricter threshold of p<0.001. Of note is the positive association at baseline at the stricter threshold, but with no associations with connectivity present for the mPFC following either ketamine or placebo. From the precuneus seed, we do still observe the positive association between connectivity and MADRS at 10 days following placebo infusions, but not in the ketamine infusion group, supporting the finding represented in the main text and **Fig. 2**.

Figure S2: Voxel-wise associations between MADRS scores and functional connectivity with the (A) mPFC and (B) Precuneus. Random Field Theory statistics, voxel threshold p<0.001 uncorrected, cluster size p<0.05 FDR corrected. For baseline, N=30. For KET Day 2 N=24, Day 10 N=27. For PLCB Day 2 N=25, Day 10 N=24.

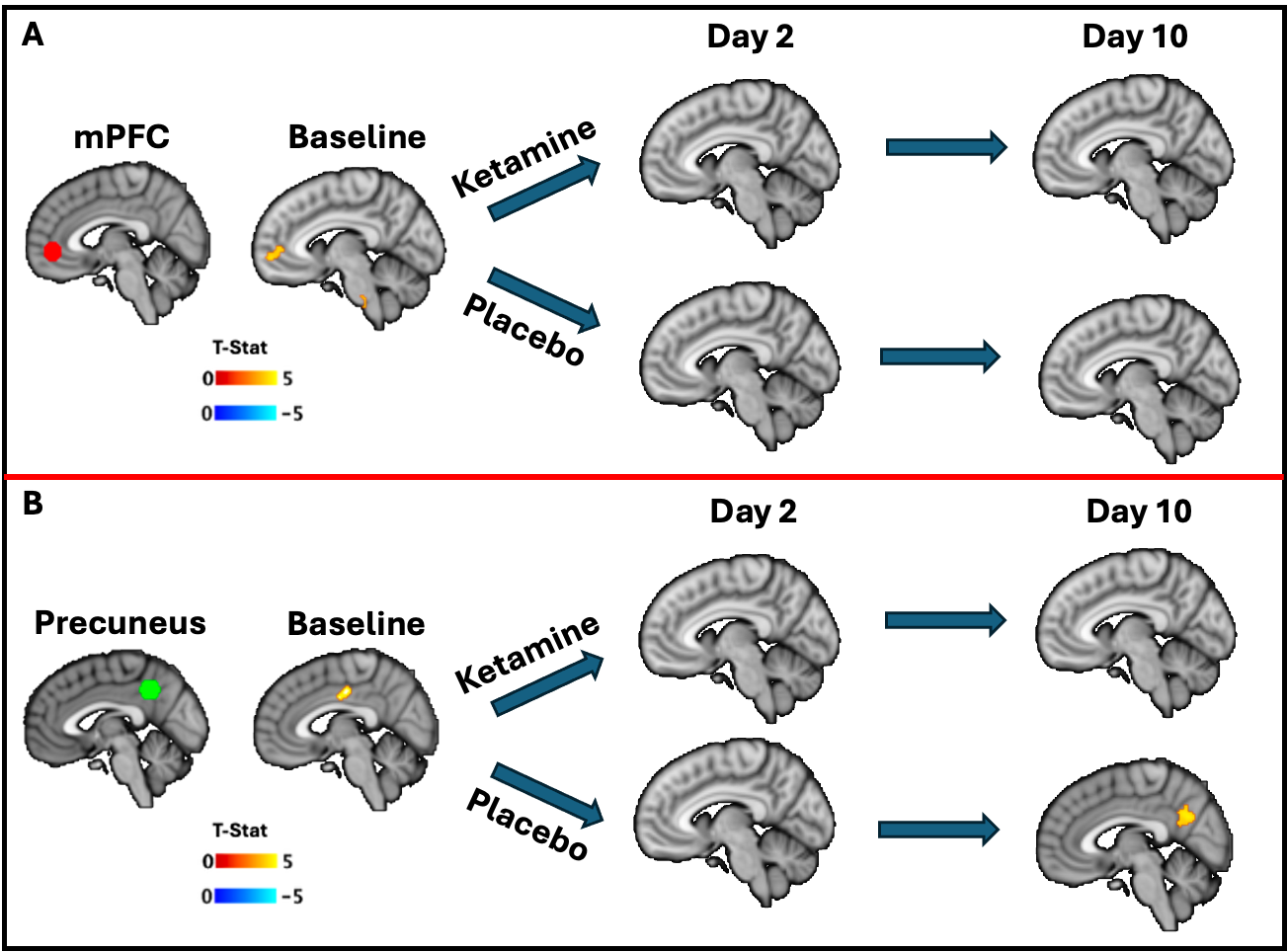

**Fig S3** illustrates a simple linear regression between the precuneus and MBC identified in the main text (**Fig. 3**) to illustrate the strong association between functional malleability (ΔFC_K2-B0_) and K10 MADRS scores. This was followed up by multilinear regression modeling in the main text (**Table 2**).

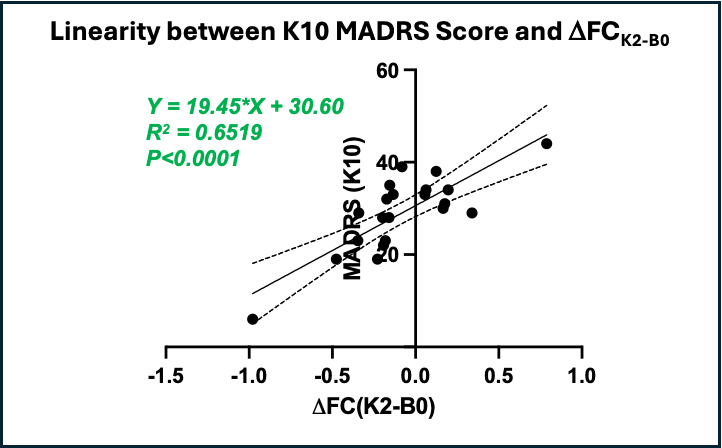

Figure S3: Voxel-wise associations between MADRS scores and functional connectivity with the (A) mPFC and (B) Precuneus. Random Field Theory statistics, voxel threshold p<0.001 uncorrected, cluster size p<0.05 FDR corrected. For baseline, N=30. For KET Day 2 N=24, Day 10 N=27. For PLCB Day 2 N=25, Day 10 N=24.

**Fig. S4** reports the QQ plot and homoscedasticity spread of our precuneus-MBC multilinear regression. Residuals demonstrated approximate normality and no evidence of substantial heteroscedasticity or influential observations.

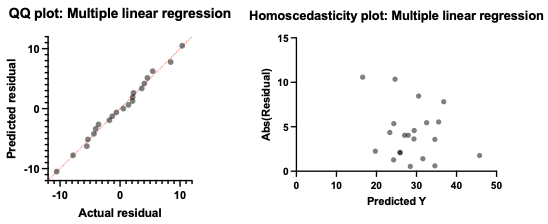

Figure S4: Multilinear regression analysis of residuals for the association of ΔFC_K2-B0_ and K10 MADRS scores. QQ plot represents the degree of normality of the residuals, and the random spread across the homoscedasticity plot reflects reasonable spread of variance.

**Fig. S5** shows connectivity changes between baseline and two-, ten- days post ketamine and placebo in the MDD group. Of note are broad similarities between ketamine and placebo infusions relative to reduced connectivity to lateral dlPFC areas, in contrast to the more unique shifts in connectivity relative to the mPFC seed reported in the main test **(Fig. 4).**

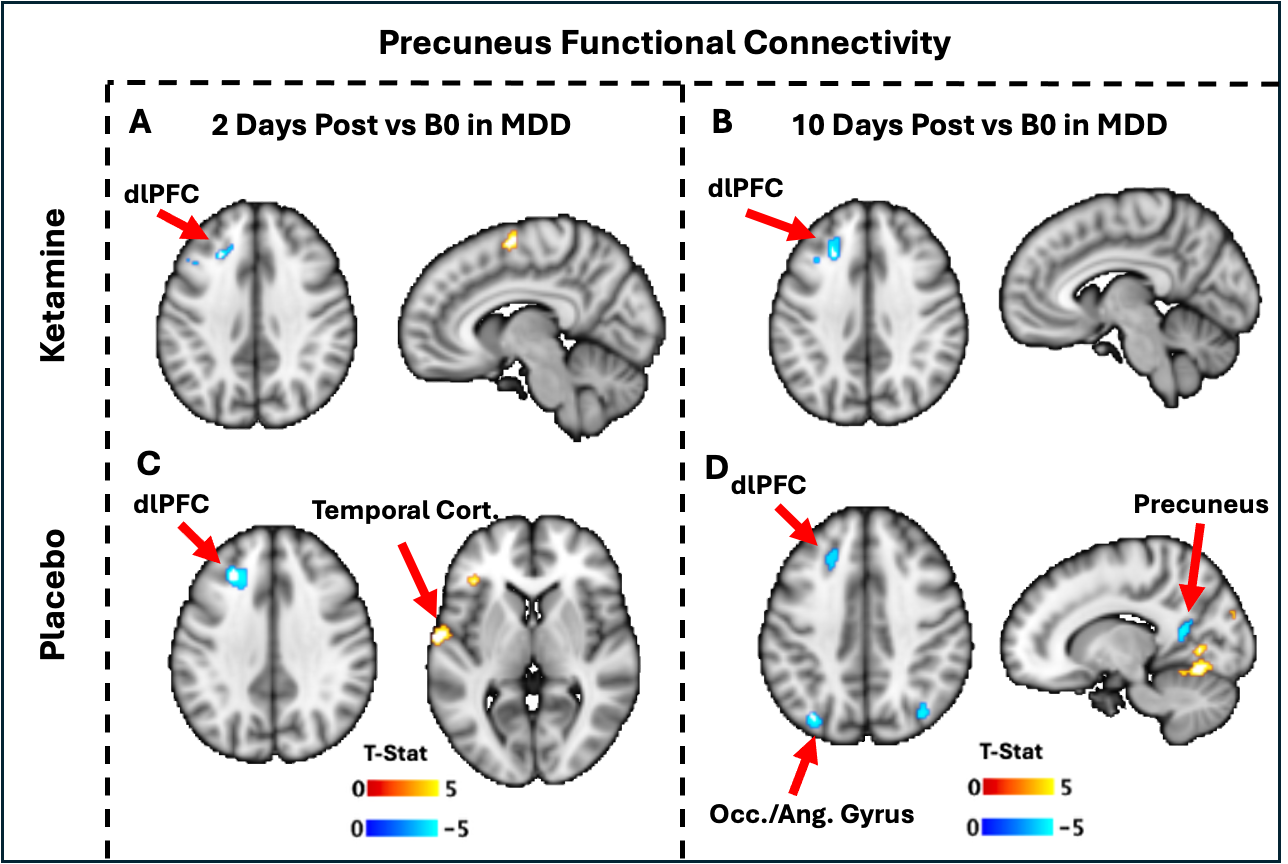

Figure S5: Precuneus seed results. Illustrated are changes in FC relative to baseline from ketamine at (A) two- and (B) ten-days post-infusion, as well as placebo at (C) two- and (D) ten-days post-infusion. Random Field Theory statistics were used, cluster-forming p < 0.001 voxel-level threshold and familywise corrected p-FDR < 0.05 cluster-size threshold.

**Fig. S6** shows sample MDD and HC maps at baseline and K10 for the mPFC seed, as well as significant differences between MDD and HC at K10. No differences between MDD and HC were observed at post-placebo timepoints.

Figure S6: Functional connectivity maps for HC and MDD groups at baseline and K10, and contrast maps for MDD>HC at K10, with significantly reduced connectivity identified in clusters of the precuneus. Random Field Theory statistics, cluster size p<0.05 FDR corrected, voxel threshold p<0.001 uncorrected. Significant differences between HC and MDD at baseline or K2 were not observed.

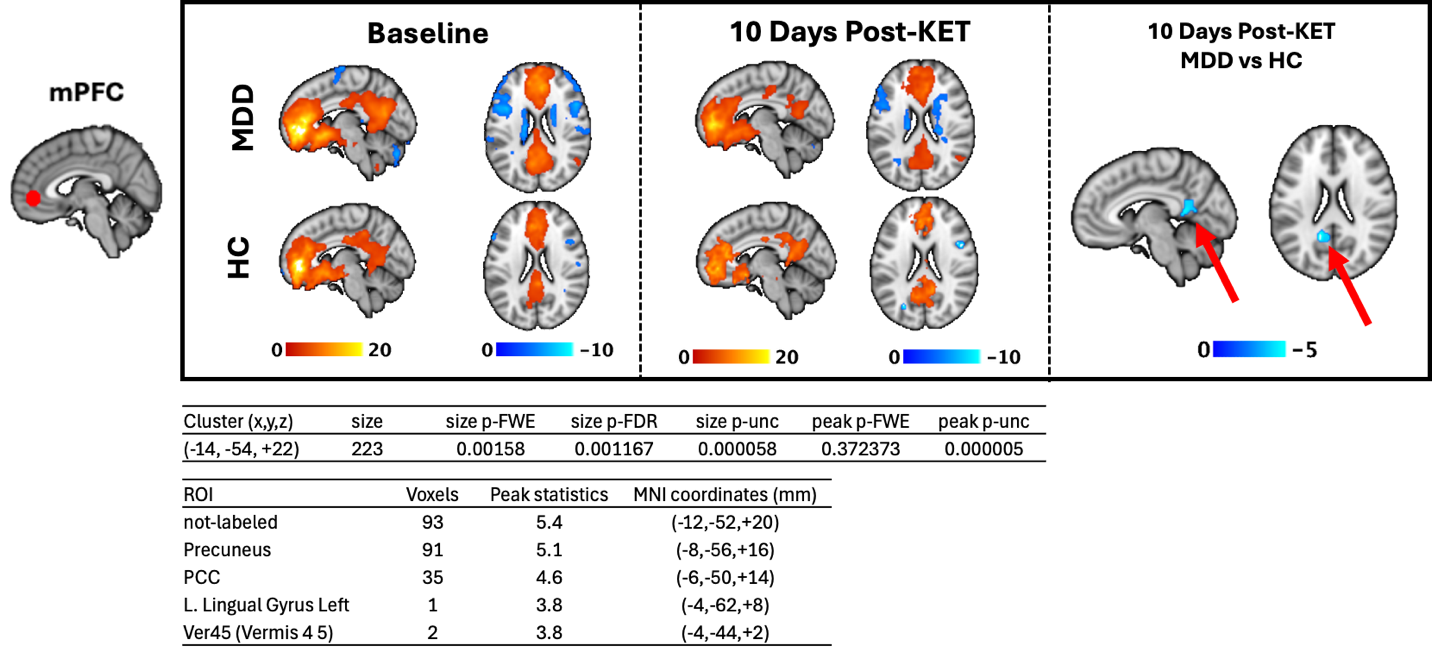

**Fig. S7** shows within HC connectivity maps that showed significant differences between timepoints. Significance was only observed for the mPFC seed when comparing K2 to B0, P2 to B0, and P10 to B0. For the precuneus seed, only a small cluster was observed with the K10 to B0 comparison.

Figure S7: Functional connectivity maps for within HC contrasts between timepoints. Random Field Theory statistics, cluster size p<0.05 FDR corrected, voxel threshold p<0.001 uncorrected. Significant differences between treatments (K2 vs P2; K10 vs P10) were not observed.

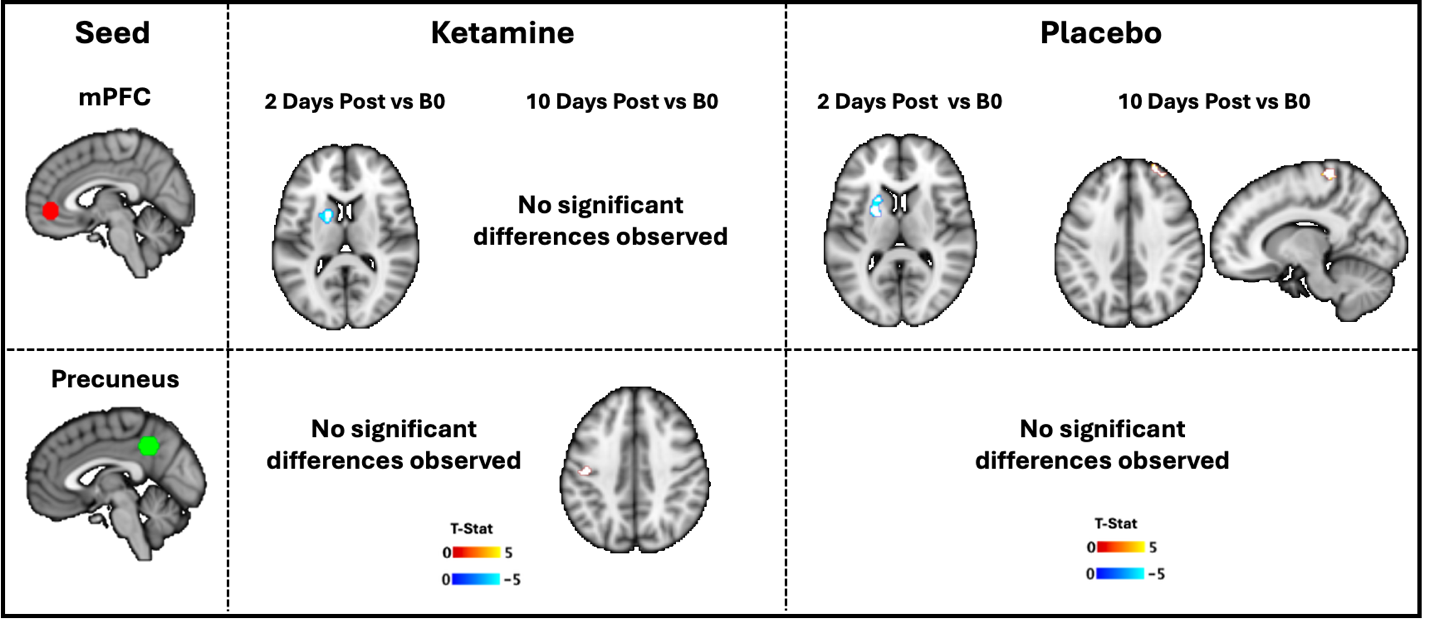
